# Documentation of trauma and adverse experiences in adults referred for ADHD assessment: a retrospective electronic health record study

**DOI:** 10.64898/2026.12.01.26369400

**Authors:** Punita Panchal, Kiki Mastroyannopoulou, Kenny Chiu, Melanie Staley

## Abstract

**Background:** Trauma and adverse experiences (TAE) are recognised correlates of ADHD, associated with adverse long-term outcomes. Evaluating their documentation in adult ADHD clinics can inform diagnostic assessment and post-diagnostic care planning.

**Aims:** This service evaluation aimed to describe how TAE-related information was documented in the electronic health records (EHRs) of adults referred to an NHS adult ADHD assessment clinic in the East of England.

**Method:** We analysed de-identified data from 8,222 patients using the Clinical Records Anonymisation and Text Extraction (CRATE) system. A keyword search of over 80 TAE-related terms was applied to 1,452,915 entries across five SystmOne sections and all time periods. Matched entries were classified as ‘Strong’, ‘Possible’, or ‘Mention only’ evidence. Descriptive analyses summarised the frequency, classification, and temporal distribution of matched entries.

**Results:** TAE-related entries were found in 19.3% of patients (10,843 matched entries). At patient level, 14.75% showed ‘Strong’ and 4.55% ‘Possible’ evidence. Most content (80%) was in free-text fields and concentrated in 2021–2024, having risen approximately ten-fold in 2020–2021; where team metadata was available, it clustered in crisis-focused services. The proportion was closely associated with record completeness, rising to 37.4% in patients with at least 50 entries and 72.2% in those with any free-text documentation.

**Conclusions:** In an NHS adult ADHD assessment clinic, most patients had no trauma– or adversity-related documentation. This possibly reflects infrequent and reactive recording rather than an absence of adversity. Structured enquiry at referral, staff training, and EHR template development offer possible routes towards a more trauma-sensitive ADHD assessment service.

## Introduction

### Background

Attention-deficit/hyperactivity disorder (ADHD) is one of the most common neurodevelopmental conditions, presenting in around 5% of children and 2 to 3% of adults.^1^ It frequently persists into adulthood, with up to 70% of those diagnosed continuing to experience symptoms and associated functional impairment in adulthood, even where they no longer meet the full diagnostic criteria.^2,3^ In England, recorded ADHD diagnoses and prescriptions have risen sharply over the past two decades, with the steepest relative increases among adults.^4^ There is no national standard for how quickly an ADHD assessment should follow referral, and waits vary widely: some people wait more than two years, and in parts of the country waits have grown to as long as ten to fifteen years.^5^

ADHD frequently co-occurs with trauma and adverse experiences (TAE) across the lifespan. The relationship between TAE and ADHD is not fully understood and may run in both directions. In childhood, a large survey using parent-reported measures found that 16% of children with ADHD had experienced four or more adverse childhood experiences, compared with fewer than 5% of children without ADHD, and this burden increased with ADHD severity.^6^ Beyond prevalence, a growing body of work links early adversity to the later emergence and severity of attentional, emotional, and behavioural difficulties, though this evidence is largely correlational and drawn from childhood samples, so its bearing on adults reaching assessment is uncertain.^7–9^ In adulthood, ADHD is in turn associated with a heightened risk of accidental injury and other adverse outcomes,^10,11^ and is frequently accompanied by post-traumatic stress and other trauma-related difficulties.^12^ Yet in adult mental health services more broadly, most service users are rarely asked about abuse or neglect, and only a minority of cases known to researchers appear anywhere in clinical records.^13^ Trauma can also produce or intensify features that resemble ADHD, such as inattention, restlessness, and difficulty regulating emotions.^14,15^ What is less clear is how TAE information is captured in the ADHD assessment pathway. To our knowledge, no published study has examined this clinical practice issue.

### Service context

A service evaluation was conducted to examine how TAE are captured in the records of adults referred for ADHD assessment in a large NHS mental health trust in the East of England (hereafter ‘the Trust’). Its Adult ADHD Assessment Clinic offers diagnostic assessment and post-diagnostic support for adults aged 18 and over referred for possible ADHD. Referrals come through Primary Care Mental Health Services, after which the person completes a questionnaire pack before assessment. Demand greatly exceeds capacity, and people typically wait up to five years, which, against the national picture, is long but not unusual. The questionnaire pack is built around ADHD screening measures and does not ask about adverse experiences or wider psychosocial history, so TAE are not routinely recorded or evaluated before assessment. This leaves unanswered questions about referred patients’ experiences of TAE.

### The present evaluation

Routinely collected electronic health record (EHR) data offer a practical way to examine what is, and is not, recorded in a service.^16,17^ In this evaluation, TAE encompasses three categories of experience recorded in the Trust’s electronic records. The first is trauma and its related diagnoses, such as post-traumatic stress disorder. The second is the adverse childhood experiences described by Felitti et al,^18^ such as abuse, neglect, and household dysfunction. The third is experiences that surface in adult services as safeguarding or vulnerability concerns, such as exploitation or involvement with the care system. These are documented inconsistently and often interchangeably in free text. Analysing this material can show whether, where, and in what form TAE information is recorded, providing insight to inform the development of more trauma-sensitive ADHD assessment and post-diagnostic support.

This service evaluation aimed to describe how TAE are documented among these adults: how many have any TAE recorded, where in the record it appears, which services record it, and whether the amount recorded has changed over time. TAE is deliberately not limited by age. It covers experiences in childhood, such as maltreatment, and in adulthood, such as intimate partner violence. Where we refer specifically to childhood, we use ‘childhood trauma’ for traumatic experiences before the age of 18 and ‘early adversity’ for the broader set of adverse childhood circumstances.

## Method

### Study design

This was a retrospective service evaluation of routinely collected clinical data from the Adult ADHD Assessment Clinic. It examined how TAE-related information was recorded across patients’ electronic health records, using a structured keyword search followed by manual classification of matched entries. The evaluation is reported in line with the STROBE statement^19^ and its RECORD extension for observational studies using routinely collected health data.^20^

### Data sources and participants

Adults on the clinic’s waiting list and active caseload at the point of data extraction were included (N = 8,222), with no exclusion criteria. Referral and assessment status at the point of extraction could not be reliably distinguished from the available metadata. All accessible SystmOne records were retrieved, covering contacts with any Trust service across the lifespan rather than the ADHD clinic alone. Data were extracted in September 2025 from SystmOne (TPP, Leeds, UK), a widely used NHS clinical information system that holds patient data of several types within one longitudinal record.

Five SystmOne sections were searched, covering coded findings, structured templates, coded observations, coded procedures, and free-text entries (see Table 2). Data were de-identified using the Clinical Records Anonymisation and Text Extraction (CRATE) system,^21^ implemented by the Trust’s Information and Performance team. CRATE pseudonymises identifiers and removes identifiable detail from free text, producing a research-ready dataset with no directly identifiable information.

### Search strategy

A predefined filter of over 80 TAE-related terms was applied to all text-bearing fields in the five sections. The search was written in SQL and run in Microsoft SQL Server Management Studio 18 within the Trust’s secure environment, using partial-match queries (the SQL LIKE operator with wildcards) to capture variant spellings, clinical shorthand, and embedded phrases.

Terms were drawn from the literature on childhood adversity, safeguarding, and trauma-informed care; the list was developed by the first author and reviewed by the supervisory team before application. Terms were grouped into eight categories: (1) trauma and stress-related terms; (2) abuse and neglect; (3) violence and coercive control; (4) parental substance misuse; (5) parental imprisonment; (6) exploitation, grooming, and trafficking; (7) adverse childhood experiences and safeguarding involvement; and (8) care-system experience, such as looked-after-child status, foster care, and care leavers. Categories 7 and 8 correspond to the adult safeguarding and vulnerability indicators referred to in the Introduction. The full term list and SQL code are in Supplementary File 1.

### Classification of the quality of TAE evidence

Matched entries were classified after extraction by the first author (PP) to grade the strength of evidence for TAE, using a three-tier framework (Supplementary File 2). Strong evidence denoted explicit documentation of trauma exposure, such as confirmed diagnoses, direct disclosures, or statutory safeguarding involvement; Possible evidence denoted indirect or insufficiently specified references; and Mention only denoted keywords appearing in denials or routine enquiry, or only as non-specific vulnerability language; these entries were excluded from analyses of documented evidence. These tiers grade the evidentiary strength of the documentation itself, not the certainty of trauma exposure.

The framework was developed iteratively and piloted on a subset of matched entries to refine category boundaries before being applied to the full dataset. After manual classification, an automated keyword-to-tier mapping (Supplementary File 2) was run as an approximate consistency check; because partial matching means an entry can contain terms mapped to several tiers, this check was indicative only. Where a patient had entries at more than one tier, the highest tier was used for patient-level classification. To assess the reliability of the Strong-evidence tier, a random sample of 150 Strong-evidence entries was re-reviewed by the first author (PP), blind to the original rating, and judged as a true or false positive; this constituted a repeat precision check by the same rater rather than independent validation. Precision and its 95% confidence interval (Wilson method) were calculated in Microsoft Excel.

### Statistical analysis

Analyses were descriptive, with no inferential statistical tests. Using SQL queries in Microsoft SQL Server Management Studio 18, we calculated the proportion of patients with any trauma– or adversity-related documentation, the distribution of entries across evidence tiers, documentation volume by year and tier, and the distribution of entries across SystmOne sections, organisational groups, clinical teams, and template types. Because many patients had limited clinical contact and sparse records, the absence of TAE terms was not taken to indicate no trauma history. To examine how this affected the overall proportion, we ran a sensitivity analysis that recalculated the proportion with documentation after restricting the sample to patients with progressively more clinical contact, indexed first by total number of entries and separately by the presence of any free-text entry.

### Ethical standards

The authors assert that all procedures contributing to this work comply with the ethical standards of the relevant national and institutional committees on human experimentation and with the Helsinki Declaration of 1975, as revised in 2013. The project was classified and approved as a service evaluation by the CPFT Adults Specialist Mental Health (ASMH) governance group and registered with the CPFT Clinical Effectiveness team (registration number ASMH/56/23-24, approved 29 January 2024), and was reviewed and approved by the Faculty of Medicine and Health Sciences Research Ethics Subcommittee (FMH S-REC) at the University of East Anglia (application ID ETH2425-1012, approved 9 December 2024). All data were de-identified at source by the CPFT Information and Performance team using the CRATE system prior to any researcher access. Pseudonymised identifiers were retained solely within the Trust’s secure environment and were not shared outside the Trust. Analysis was conducted on encrypted NHS devices in accordance with the Data Protection Act 2018 and UK GDPR. Individual patient consent was not sought because the evaluation analysed de-identified, routinely collected records with no researcher access to identifiable information. This approach was approved through the governance and ethics reviews described above.

## Results

### Sample overview

The dataset comprised 8,222 unique patients registered with the Adult ADHD Assessment Clinic. Across these patients, 1,452,915 EHR entries were reviewed. Of the 8,222 patients, 1,587 (19.3%) had at least one entry containing a TAE-related term. A total of 10,843 TAE-related entries were retrieved across the full sample.

### Patient-level classification

At patient level, each individual was assigned the highest evidence tier recorded across all of their matching entries. Of the 1,587 patients with any TAE-related documentation, 1,213 (14.75% of the total sample) were classified as ‘Strong evidence’, meaning their records contained explicit documentation of trauma exposure such as confirmed diagnoses, direct disclosures of abuse or neglect, and/or statutory safeguarding involvement. A further 374 patients (4.55%) were classified as ‘Possible evidence’, where documentation referenced TAE-related concepts without sufficient context to confirm exposure. No patients were classified as ‘Mention only’ at patient level; the six Mention-only entries shown in the tables belonged to patients who also had higher-tier entries. The remaining 6,635 patients (80.70%) had no documented TAE-related terms (Table 1). In the repeat precision check of 150 Strong-evidence entries described in the Methods, 149 were confirmed as true positives, giving a precision of 99.3% (95% CI [96.3, 99.9]).

Table 1.

| *A: Patient-level classification of TAE documentation* |  |  |  |
| **Trauma evidence level** | **Unique patients (n)** | **Percentage of total sample (%)** |  |
|---|---|---|---|
| No trauma evidence | 6,635 | 80.70 |  |
| Strong evidence | 1,213 | 14.75 |  |
| Possible evidence | 374 | 4.55 |  |
| Mention only | 0 | 0.00 |  |
| **Total** | **8,222** | **100.00** |  |
| *B: TAE Documentation Rate by Volume of Clinical Documentation* |  |  |  |
| **Denominator** | **Patients (n)** | **Trauma-positive (n)** | **Documentation rate** |
| Full cohort | 8,222 | 1,587 | 19.3% |
| ≥10 total entries | 6,464 | 1,587 | 24.6% |
| ≥20 total entries | 5,712 | 1,579 | 27.6% |
| ≥50 total entries | 3,812 | 1,425 | 37.4% |
| ≥1 free-text entry | 1,786 | 1,289 | 72.2% |

*Note.* Panel (A): patient-level classification reflects the highest evidence tier recorded across all matching entries for each individual. Panel (B): 'trauma-positive' denotes patients with at least one Strong- or Possible-evidence entry; the full cohort row reproduces the headline 19.3% (1,587/8,222). Total entries were counted across the five searched SystmOne sections (n = 1,452,915). Rates are documentation rates, not prevalence estimates, and free-text presence indexes both clinical contact and the opportunity for narrative documentation. Percentages are calculated against the total sample of 8,222 patients unless stated otherwise. TAE = trauma and adverse experiences.

### Sensitivity to documentation volume

We examined how the documentation rate varied with the volume of each patient’s record. Patients with at least one trauma– or adversity-related entry had substantially fuller records than those with none (median = 221 versus 28 total entries); every patient with any TAE documentation had at least 10 total entries. When the sample was limited to patients with progressively more clinical contact, the proportion with TAE documentation rose from 19.3% across the full cohort to 24.6% (≥10 entries), 27.6% (≥20 entries), and 37.4% (≥50 entries). Among the 1,786 patients with any free-text documentation (the field type in which most TAE content was recorded), 72.2% had at least one TAE-related entry (Table 1).

### Frequency of TAE-related terms

Across the 10,843 matched entries, the most frequently identified term was ‘abuse’ (n = 11,126), followed by ‘neglect’ (n = 5,095), ‘risk of abuse’ (n = 2,854), and ‘safeguarding’ (n = 2,365). Other common terms included ‘custody’ (n = 1,543), ‘trauma’ (n = 1,031), and ‘exploitation’ (n = 832). Clinically significant but less frequent terms included ‘looked after child’ (n = 373), ‘grooming’ (n = 131), ‘county lines’ (n = 39), and ‘MASH’ (Multi-Agency Safeguarding Hub; n = 31). A single entry can contain a term more than once and several different terms. Instance counts therefore reflect all occurrences across the dataset, including within enquiry-only and negated statements; they exceed the 10,843 matched entries and should not be summed to a total of entries (Supplementary File 3).

### Temporal trend

Figure 1 shows that documentation of TAE-related content was sparse across the period 2007–2019, with fewer than 80 entries recorded in any individual year. A marked increase began in 2020 (n = 137) and accelerated sharply from 2021, when entries rose to 1,353, representing an approximately ten-fold increase on the preceding year. Entries remained high through 2022 (n = 2,538), 2023 (n = 2,380), and 2024 (n = 2,600), with these four years accounting for 8,871 entries, representing 81.8% of all TAE-related documentation retrieved. Entries from 2025 (n = 312) reflect only a partial year at the time of data extraction.

**Figure 1.**
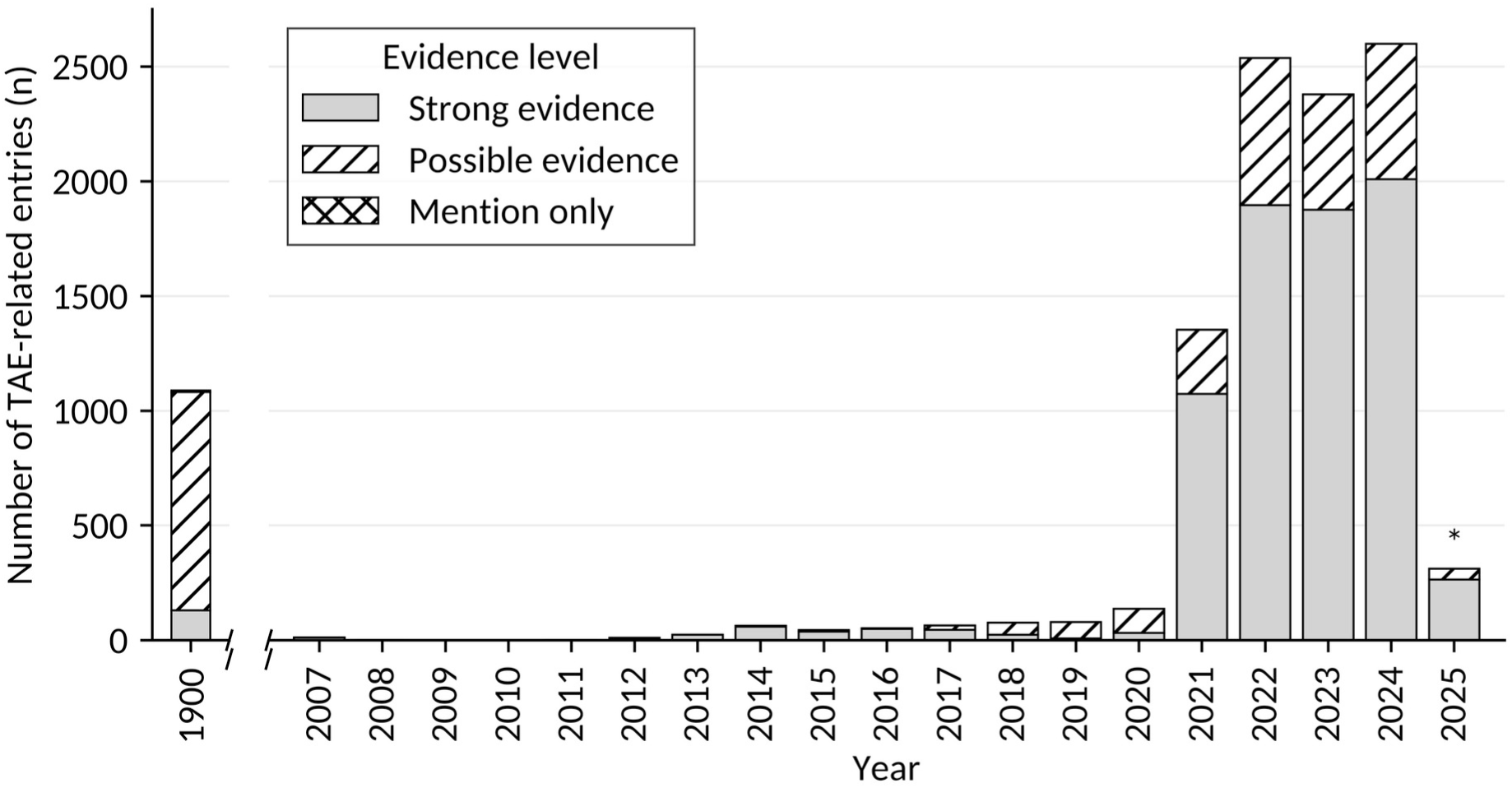
TAE documentation over time by evidence level, 2007–2025 Stacked bar chart showing annual counts of TAE-related entries by evidence tier, 2007–2025. Strong evidence = explicit documentation of trauma, including confirmed diagnoses, direct disclosures of abuse or neglect, or statutory safeguarding involvement; Possible evidence = indirect or contextually insufficient references to TAE-related concepts; Mention only = keyword present in an explicit denial, routine enquiry, or non-specific vulnerability language (see Methods for full criteria). The 1,088 entries carrying the placeholder date ‘1900’ (a SystmOne system default for missing event dates) are shown separately to the left of the axis break and excluded from trend interpretation. *2025 represents a partial year at the time of data extraction.

The composition of evidence tiers shifted over time. Before 2018, the small annual counts comprised mainly ‘Strong evidence’ entries concentrated in individual clinical contacts; between 2018 and 2020, ‘Possible evidence’ entries predominated. From 2021 onwards, Strong-evidence entries again predominated in each year, reflecting documentation with greater clinical specificity, including confirmed diagnoses, formal abuse disclosures, and safeguarding referrals. A total of 1,088 entries carried the date value ‘1900’, which is a SystmOne system default assigned when the event date field is blank or missing. These entries were retained in the overall dataset for completeness but excluded from all year-on-year trend analyses (Supplementary File 4). As undated entries cannot be assigned to any year, their exclusion cannot alter the shape of the observed temporal trend, although it reduces the totals underlying it; if undated entries are disproportionately older legacy records, counts in earlier years may be selectively understated, which should be borne in mind when interpreting the rise.

### Documentation sources

The large majority of TAE-related entries were recorded in free-text fields. S1_FreeText accounted for 8,670 of 10,843 entries (80.0%), with the remaining entries distributed across S1_Coded_Finding (n = 990; 9.1%), S1_Coded_Procedure (n = 95; 0.9%), and entries with no mappable source (n = 1,088; 10.0%), the last group corresponding entirely to the undated ‘1900’ entries described above. No TAE-related entries were identified in S1_Coded_Observations or S1_Templates as standalone sections. Template-associated entries were predominantly captured through S1_FreeText fields linked to named questionnaires; source section, template, and team are recorded in separate metadata fields, so entries without a mappable source section may still carry template or team identifiers (Table 2).

Table 2.

| *A: TAE documentation by source section in the electronic health record* |  |  |  |  |
| **EHR section** | **Mention only (n)** | **Possible evidence (n)** | **Strong evidence (n)** | **Total (n)** |
|---|---|---|---|---|
| S1_Coded_Finding | — | 689 | 301 | 990 |
| S1_Coded_Procedure | — | 45 | 50 | 95 |
| S1_FreeText | — | 1,587 | 7,083 | 8,670 |
| Untagged / no source | 6 | 951 | 131 | 1,088 |
| **Total** | **6** | **3,272** | **7,565** | **10,843** |
| *B: TAE documentation across structured templates and questionnaires (selected)* |  |  |  |  |
| **Template / questionnaire name** | **Mention only (n)** | **Possible evidence (n)** | **Strong evidence (n)** | **Total (n)** |
| Adults & OPMH FRS Telephone Triage | — | 3 | 2,617 | 2,620 |
| Trust Risk Assessment | 5 | 780 | 213 | 998 |
| LADs: Adult Vulnerability Screen | — | 142 | 97 | 239 |
| FRS Frequent Caller Triage | — | 97 | 3 | 100 |
| International Trauma Questionnaire | — | 12 | 2 | 14 |
| Untagged / no template name | — | 1,921 | 4,526 | 6,447 |
| **Total (selected templates)** | **5** | **2,955** | **7,458** | **10,418** |
| *C: TAE documentation by named clinical team (selected teams)* |  |  |  |  |
| **Team name** | **Mention only (n)** | **Possible evidence (n)** | **Strong evidence (n)** | **Total (n)** |
| First Response Service | 1 | 122 | 2,573 | 2,696 |
| Liaison and Diversion Service | — | 331 | 211 | 542 |
| CRHTT North | — | 43 | 6 | 49 |
| Perinatal South | — | 36 | 7 | 43 |
| Adult ADHD | — | 7 | 36 | 43 |
| Untagged / no team identifier | — | 1,960 | 4,564 | 6,524 |
| **Total (selected teams)** | **1** | **2,499** | **7,397** | **9,897** |

*Note.* Panel (A): S1\_Coded\_Finding = coded diagnoses and clinical problems; S1\_Coded\_Procedure = coded clinical actions and interventions; S1\_FreeText = narrative notes and correspondence. S1\_Templates and S1\_Coded\_Observations yielded no matched entries and are not shown. Untagged entries had no mappable source section, corresponding entirely to the undated '1900' entries described in the text. Panel (B): only templates contributing ≥14 entries are shown; full template-level data are provided in Supplementary File 6. Untagged entries were not associated with a named template. Panel (C): only teams contributing ≥43 entries are shown; full team-level data are provided in Supplementary File 7. Untagged entries had no team identifier recorded in SystmOne metadata (e.g. legacy imports). Counts reflect TAE-related entries, not unique patients. ADHD = attention-deficit/hyperactivity disorder; CRHTT = Crisis Resolution and Home Treatment Team; FRS = First Response Service; LADs = Liaison and Diversion Service; OPMH = Older People's Mental Health.

### Distribution across Trust organisational groups

Where organisational metadata was recorded, Trust organisational Group 4 (Adult and Specialist Mental Health) contributed the highest number of identifiable entries (n = 4,563), followed by Group 2 (Children, Young People and Families; n = 510) and Group 1 (Older People’s and Adult Community; n = 93). Full breakdowns by Trust organisational group and by documenting service are provided in Supplementary File 5.

### Clinical teams

Where team-level metadata was available, the First Response Service contributed the largest number of trauma-containing entries (n = 2,696), of which 2,573 (95.4%) were classified as Strong evidence. The Liaison and Diversion Service contributed 542 entries (38.9% Strong evidence), and the Crisis Resolution and Home Treatment Team (CRHTT) North contributed 49 entries. Perinatal South contributed 43 entries, and the Adult ADHD team itself contributed 43 entries, of which 36 (83.7%) were classified as Strong evidence. A total of 6,524 of the 10,843 matched entries (60.2%) lacked a team identifier (Table 2; full data in Supplementary File 7).

### Structured templates and questionnaires

Among entries associated with named structured templates, the Adults and OPMH FRS Telephone Triage template accounted for the largest contribution (n = 2,620), with 2,617 (99.9%) classified as Strong evidence. The Trust Risk Assessment had 998 entries (21.3% Strong evidence), and the LADs Adult Vulnerability Screen had 239 entries (40.6% Strong evidence). The International Trauma Questionnaire had 14 entries. The majority of all 10,843 matched entries (n = 6,447; 59.5%) were not associated with any named template, consistent with the predominance of free-text documentation observed across the dataset (Table 2; full data in Supplementary File 6).

## Discussion

This service evaluation produced three principal findings. First, only about one in five adults referred for ADHD assessment (19.3%) had any trauma or adversity recorded in their electronic health record. Where it was recorded, it was usually clinically significant, with most entries meeting the threshold for Strong evidence, classified with high precision in a repeat check of a sample (99.3%, 95% CI [96.3, 99.9]). Second, this recording was unevenly distributed, concentrated in free-text fields, in crisis-focused teams, and in 2021–2024, having risen approximately ten-fold between 2020 and 2021. Third, the low overall rate was strongly associated with how much was recorded about each patient, rising to 37.4% in patients with at least 50 entries and 72.2% in those with any free-text documentation, consistent with under-recording rather than an absence of adversity. Taken together, these findings are consistent with reactive rather than systematic documentation of TAE in this pathway, and suggest that routine records may understate what fuller enquiry would identify.

### The value and limits of routinely collected EHR data

Routinely collected electronic health data are a valuable resource for generating evidence that can inform evidence-based service development, particularly on service gaps, health inequities, and under-served populations. Because they capture what actually happens in real clinical settings rather than in controlled conditions, they can address research-to-practice gaps in ways conventional trials cannot.^16^ This is especially relevant to documentation practices, where the finding itself is the object of inquiry.

The approach used here is consistent with established NHS mental health record research. As Perera et al^17^ demonstrated in the South London and Maudsley (SLaM) Case Register, combining SQL-based text search with manual coding is a validated, scalable means of extracting clinically meaningful information from predominantly free-text records. Both approaches are fundamentally constrained by the quality and completeness of what clinical staff record, an inherent characteristic of routinely collected data that must be foregrounded in interpretation.^16^

A further consideration is the risk of ‘data absenteeism’:^16^ patients not in contact with services, or with only sparse administrative records, are effectively invisible to any EHR-based analysis. The 80.70% with no documentation typically had sparse records with limited documented clinical contact, so the absence of TAE-related terms is largely uninformative about their actual experiences. This is consistent with the sensitivity analysis reported above, in which the documentation rate rose from 19.3% to 37.4% among patients with at least 50 entries, and to 72.2% among those with any free-text entry. However, patients with fuller records are likely to differ systematically in clinical complexity, service contact, and opportunity for documentation, so these higher proportions should not be taken as closer to the underlying prevalence of adversity. These remain documentation rather than prevalence estimates, and mitigate but do not eliminate data absenteeism.

### TAE documentation patterns and their clinical meaning

The concentration of TAE entries in First Response, Liaison and Diversion, and CRHTT services suggests that trauma disclosures are most likely to be captured at moments of crisis, when individuals are most distressed and most likely to be in contact with urgent or emergency services. This is consistent with systematic review evidence that most users of adult mental health services are rarely asked about abuse or neglect, so what is recorded depends largely on unprompted disclosure during clinical contacts.^13^ These team-level comparisons rest on the minority of entries with team metadata and should be interpreted in light of the missingness described in the Limitations.

This pattern has an important corollary. For patients who have not reached crisis, trauma may go entirely unrecorded throughout years on a waiting list. The ADHD pathway itself contributed only 43 TAE-related entries, mostly Strong evidence, suggesting that when ADHD clinicians do encounter and record trauma they do so meaningfully, but that such encounters are rare in standard waiting-list management. Because referral and assessment status could not be distinguished, many of these patients may not yet have been seen by the ADHD team, and the low count should not be read as clear evidence of a pathway failure. Even so, without a systematic prompt to enquire about adversity and a template to capture the response, the documentation of trauma depends on the circumstances of individual contacts rather than being embedded in routine practice.

The sharp rise from 2021 onwards, from 137 entries in 2020 to 1,353 in 2021 and over 2,500 in each of 2022 and 2024, is reported here as absolute annual counts, which are also affected by caseload growth, overall documentation volume, and changes in recording practice; annual denominators were not available to compute relative rates. Possible contributors include the national policy emphasis on trauma-informed care following the NHS Long Term Plan,^22^ growing attention to the relationship between ADHD and early adversity, expanded use of structured templates, and the heightened complexity of presentations after the pandemic; this evaluation cannot identify the causes of the increase or distinguish among them. That the increase was predominantly in Strong-evidence entries suggests more clinically specific recording rather than simply more frequent use of trauma-adjacent language, though changes in templates and recording practice over the same period may also have contributed.

### Documented adversity and the wider literature

Adults with ADHD report elevated rates of trauma and adversity, and post-traumatic stress and related difficulties are common in this population.^12^ Against this background, documentation in only 19.3% of patients here, and Strong evidence in 14.75%, appears low. These figures are best understood as administrative prevalence (what appears in routine records) rather than population prevalence, a distinction emphasised in the recent independent review of mental health conditions, ADHD and autism.^23^ The true rate in this cohort is unknown, so the more informative benchmark is documentation itself. In a systematic review of adult mental health services, only 28% of abuse or neglect cases identified by researchers appeared anywhere in clinical files.^13^ If documentation understates adversity in this cohort, sparse records are unlikely to be the sole explanation, since TAE were not consistently documented even among patients with fuller records. Several factors plausibly contribute, including reluctance to disclose early in a service relationship, limited routine enquiry, the absence of structured screening tools, and documentation formats that do not prompt for psychosocial history.

This has direct formulation consequences. Trauma exposure is associated with attentional, emotional, and behavioural regulation difficulties that can resemble, and may amplify, those seen in ADHD, although this evidence is largely correlational.^8,14,23^ Where trauma is not identified, clinicians cannot account for it in formulation, risking the reduction of a complex, multidetermined presentation to a single diagnostic explanation. For a subset of patients this may mean years on an ADHD waiting list when trauma-focused intervention would have been more appropriate or should have been offered concurrently.

### Equity and intersectionality

TAE documentation gaps may not be evenly distributed. Disclosure of adversity is likely shaped by intersecting factors (gender, ethnicity, language, prior experiences with services, and degree of neurodivergence) that affect whether individuals feel safe to disclose and whether clinicians recognise and respond. Through the Social GRACES framework,^24^ any such gap would represent a potential equity issue rather than clinical oversight alone. If trauma is less likely to be identified in certain groups, their formulation and care will be correspondingly less holistic. As Chadd et al^16^ note, routinely collected data can expose such inequities because they capture non-selected, whole-population samples. A future analysis stratified by demographics could examine whether documentation rates vary by age, gender, or area-level deprivation.

### Implications for practice

These findings point to change at three levels.

At the pathway level, one possible service development is the introduction of structured enquiry about trauma and adversity as part of the post-referral questionnaire pack. This evaluation documents gaps in recording; it did not assess the effectiveness, acceptability, or safety of screening, and the value of routine screening for adverse childhood experiences remains debated, particularly regarding what should follow a positive response.^25^ Any such development would therefore require careful evaluation rather than the adoption of a specific instrument or threshold. Potential benefits include enabling parallel or alternative care pathways to be considered at the point of referral rather than after years of waiting. Such an approach is consistent with the recent independent review’s recommendation of needs-led support that does not depend on diagnosis.^23^ Potential harms and requirements include participant distress, the need for clear information and consent, capacity for structured follow-up, safeguarding arrangements, and the availability of appropriate support after disclosure.

At the documentation level, development of a SystmOne template specifically designed to capture psychosocial history and trauma enquiry across the ADHD pathway would shift documentation from incidental free-text recording to structured, searchable, comparable data. This would improve cross-team visibility, enable future audit, and create the data infrastructure needed to evaluate whether trauma identification rates improve following pathway changes and, in the longer term, whether earlier trauma identification improves formulation quality, triage accuracy, and patient outcomes, a question that warrants prospective evaluation.

At the workforce level, staff across the ADHD pathway (including primary care referrers, triage clinicians, and ADHD assessors) require training in recognising trauma presentations, conducting safe and culturally sensitive enquiry, and responding appropriately to disclosures. This is distinct from specialist trauma therapy training. It is the basic trauma awareness that should be embedded in any clinical service working with a population in which adversity is prevalent. Training alone is not sufficient. Clinicians taking on additional enquiry need organisational backing, including clear escalation routes and safety-netting for risk disclosures, protected time, and a realistic view of what other demands must be reduced to accommodate this work.

### Limitations

Several limitations must be acknowledged. First, the keyword-based search carries inherent trade-offs between sensitivity and specificity. Terms with broad everyday usage, such as ‘custody’, ‘sentence’, and ‘violence’, may have generated false positives, while adversity expressed in idiosyncratic or informal language, or in non-English terms, may have been missed. Partial-match queries also retrieve negated and enquiry-only statements (e.g. ‘no history of abuse’, ‘denies trauma’), intended to be separated at the manual classification stage. The repeat precision check reported in the Results indicated that Strong-evidence entries reliably reflected genuine adversity rather than negated or incidental matches; this check assessed precision rather than recall and did not extend to the Possible tier or to entries lacking free-text content. Recall was not quantified, as records without keyword matches were not examined. Natural language processing methods incorporating negation detection, increasingly applied in NHS EHR research,^17^ offer a route to improved recall, specificity, and classification in future work.

Second, referral status (whether a patient was on the waiting list or in active assessment at the time of data extraction) could not be reliably determined from the available metadata. This prevented comparison of TAE documentation rates between groups, which would have been clinically informative. Future evaluations should link TAE-related entries to structured referral event markers to address this gap.

Third, the classification framework was applied by a single rater without formal inter-rater reliability assessment, and the repeat precision check was conducted by the same rater; it therefore assessed positive predictive value within the Strong tier and does not establish inter-rater reliability or the accuracy of the Possible tier. Although the framework was piloted before full application, further validation was not feasible within the resource constraints of a service evaluation. Future replications of this methodology should incorporate dual rating of a randomly sampled subset to quantify inter-rater agreement.

Fourth, findings reflect documentation practice within a single NHS Trust and may not generalise to other Trusts with different EHR systems, pathway designs, or demographic profiles. Differences in EHR configuration, documentation workflows, and referral arrangements across Trusts may substantially affect what is recorded and where, limiting transferability. Replication across multiple sites would strengthen the evidence base and enable benchmarking.

Fifth, a substantial proportion of entries (over 60%) lacked team or service identifiers in the metadata, limiting the granularity of service-level analysis. This reflects broader issues of incomplete metadata recording in NHS EHR systems that have been noted elsewhere^17^ and should be addressed through improved data governance standards.

Finally, this evaluation captures what is documented, not what exists, and cannot determine whether undocumented TAE reflect limited enquiry, non-disclosure, or discussion that went unrecorded; the observed patterns are compatible with each of these.

### Conclusions

In a large EHR sample of adults referred for ADHD assessment, TAE were documented for about one in five patients, mainly in free-text notes and crisis-facing services, with a sharp rise in recent years. These are documentation rates, not prevalence estimates, and the pattern observed is consistent with reactive rather than systematic recording. Structured, trauma-informed enquiry at the point of referral, supported by staff training and EHR templates, is one possible route to fuller records and better-informed formulation and care, and warrants evaluation of its benefits, risks, and implementation requirements before adoption.

## Declarations

### Data availability

The dataset analysed in this study is not publicly available. It comprises routinely collected NHS patient records subject to information governance restrictions under the Data Protection Act 2018 and UK GDPR, and was accessed under CPFT governance approval for the purposes of this service evaluation only. De-identified aggregate data supporting the conclusions of this article are presented within the manuscript and its supplementary files. Requests for further information about the data or the governance framework should be directed to the corresponding author.

## Author contributions

PP designed the evaluation, developed the keyword search strategy and classification framework, conducted all data analysis, and drafted the manuscript. KM provided academic supervision, contributed to the interpretation of findings, and critically revised the manuscript. KC contributed to conceptualisation, methodological alignment, and critical review of the manuscript drafts. MS provided clinical oversight, facilitated governance approvals and data access, contributed to the interpretation of findings, and revised the manuscript. All authors read and approved the final manuscript.

## Transparency declaration

The lead author (P. Panchal) affirms that this manuscript is an honest, accurate, and transparent account of the study being reported; that no important aspects of the study have been omitted; and that any discrepancies from the study as planned have been explained.

## Supporting information

Supplementary Files 1 to 7 and STROBE-RECORD checklist

## Acknowledgements

The authors thank the CPFT Information and Performance team for conducting the data extraction and implementing the CRATE de-identification system. We also thank the service managers and clinical leads within the Adult ADHD Assessment Clinic and the Psychological Skills Service for their support throughout the project, and the governance teams at CPFT and the University of East Anglia for facilitating approvals.

During the preparation of this manuscript (June to July 2026) and its revision (October 2026), the first author used Claude large language models (Anthropic; Claude Opus 4.8 and Claude Fable 5), accessed at https://claude.ai, to assist with language editing, formatting, and structuring and revising the text. Claude was not used for study design, data collection, data analysis, or the interpretation of findings. All content produced with its assistance was reviewed, verified, and approved by the authors, who take full responsibility for the integrity and accuracy of the work.

## References

1. Faraone SV, Asherson P, Banaschewski T, Biederman J, Buitelaar JK, Ramos-Quiroga JA, et al. Attention-deficit/hyperactivity disorder. Nat Rev Dis Primers 2015; 1: 15020.

2. Faraone SV, Biederman J, Mick E. The age-dependent decline of attention-deficit hyperactivity disorder: a meta-analysis of follow-up studies. Psychol Med 2006; 36(2): 159–65.

3. Cortese S, Bellgrove MA, Brikell I, Franke B, Goodman DW, Hartman CA, et al. Attention-deficit/hyperactivity disorder (ADHD) in adults: evidence base, uncertainties and controversies. World Psychiatry 2025; 24(3): 347–71.

4. McKechnie DGJ, O’Nions E, Dunsmuir S, Petersen I. Attention-deficit hyperactivity disorder diagnoses and prescriptions in UK primary care, 2000–2018: population-based cohort study. BJPsych Open 2023; 9(4): e121.

5. NHS England. Report of the Independent ADHD Taskforce: Part 1. NHS England, 2025 (https://www.england.nhs.uk/long-read/report-of-the-independent-adhd-taskforce-part-1/).

6. Brown NM, Brown SN, Briggs RD, Germán M, Belamarich PF, Oyeku SO. Associations between adverse childhood experiences and ADHD diagnosis and severity. Acad Pediatr 2017; 17(4): 349–55.

7. Björkenstam E, Björkenstam C, Jablonska B, Kosidou K. Cumulative exposure to childhood adversity, and treated attention-deficit/hyperactivity disorder: a cohort study of 543 650 adolescents and young adults in Sweden. Psychol Med 2018; 48(3): 498–507.

8. Craig SG, Bondi BC, O’Donnell KA, Pepler DJ, Weiss MD. ADHD and exposure to maltreatment in children and youth: a systematic review of the past 10 years. Curr Psychiatry Rep 2020; 22(12): 79.

9. Zhang N, Gao M, Yu J, Zhang Q, Wang W, Zhou C, et al. Understanding the association between adverse childhood experiences and subsequent attention deficit hyperactivity disorder: a systematic review and meta-analysis of observational studies. Brain Behav 2022; 12(10): e2748.

10. Barkley RA, Fischer M. Hyperactive child syndrome and estimated life expectancy at young adult follow-up: the role of ADHD persistence and other potential predictors. J Atten Disord 2019; 23(9): 907–23.

11. Faraone SV, Banaschewski T, Coghill D, Zheng Y, Biederman J, Bellgrove MA, et al. The World Federation of ADHD International Consensus Statement: 208 evidence-based conclusions about the disorder. Neurosci Biobehav Rev 2021; 128: 789–818.

12. Spencer AE, Faraone SV, Bogucki OE, Pope AL, Uchida M, Milad MR, et al. Examining the association between posttraumatic stress disorder and attention-deficit/hyperactivity disorder: a systematic review and meta-analysis. J Clin Psychiatry 2016; 77(1): 72–83.

13. Read J, Harper D, Tucker I, Kennedy A. Do adult mental health services identify child abuse and neglect? A systematic review. Int J Ment Health Nurs 2018; 27(1): 7–19.

14. Szymanski K, Sapanski L, Conway F. Trauma and ADHD – association or diagnostic confusion? A clinical perspective. J Infant Child Adolesc Psychother 2011; 10(1): 51–9.

15. Weinstein D, Staffelbach D, Biaggio M. Attention-deficit hyperactivity disorder and posttraumatic stress disorder: differential diagnosis in childhood sexual abuse. Clin Psychol Rev 2000; 20(3): 359– 78.

16. Chadd K, Caute A, Pettican A, Enderby P. Operationalising routinely collected patient data in research to further the pursuit of social justice and health equity: a team-based scoping review. BMC Med Res Methodol 2025; 25: 14.

17. Perera G, Broadbent M, Callard F, Chang C-K, Downs J, Dutta R, et al. Cohort profile of the South London and Maudsley NHS Foundation Trust Biomedical Research Centre (SLaM BRC) Case Register. BMJ Open 2016; 6(3): e008721.

18. Felitti VJ, Anda RF, Nordenberg D, Williamson DF, Spitz AM, Edwards V, et al. Relationship of childhood abuse and household dysfunction to many of the leading causes of death in adults: the Adverse Childhood Experiences (ACE) Study. Am J Prev Med 1998; 14(4): 245–58.

19. von Elm E, Altman DG, Egger M, Pocock SJ, Gøtzsche PC, Vandenbroucke JP. The Strengthening the Reporting of Observational Studies in Epidemiology (STROBE) statement: guidelines for reporting observational studies. Lancet 2007; 370(9596): 1453–7.

20. Benchimol EI, Smeeth L, Guttmann A, Harron K, Moher D, Petersen I, et al. The REporting of studies Conducted using Observational Routinely-collected health Data (RECORD) statement. PLoS Med 2015; 12(10): e1001885.

21. Cardinal RN. Clinical records anonymisation and text extraction (CRATE): an open-source software system. BMC Med Inform Decis Mak 2017; 17: 50.

22. NHS England. The NHS Long Term Plan. NHS England, 2019 (https://www.longtermplan.nhs.uk/).

23. Department of Health and Social Care. Independent review into mental health conditions, ADHD and autism: final report. DHSC, 2026 (https://www.gov.uk/government/publications/independent-review-into-mental-health-conditions-adhd-and-autism-final-report).

24. Burnham J. Developments in Social GRRRAAACCEEESSS: visible–invisible and voiced–unvoiced. In Culture and Reflexivity in Systemic Psychotherapy: Mutual Perspectives (ed I-B Krause): 139–60. Karnac Books, 2012.

25. Finkelhor D. Screening for adverse childhood experiences (ACEs): cautions and suggestions. Child Abuse Negl 2018; 85: 174–9.

