## Supplementary Files 1 to 7 and STROBE-RECORD checklist for "Documentation of trauma and adverse experiences in adults referred for ADHD assessment: a retrospective electronic health record study"

### Supplementary File 1

*Documentation of trauma and adverse experiences in adults referred for ADHD assessment: a retrospective electronic health record study*


Panchal P, Mastroyannopoulou K, Chiu K, Staley M


#### Search terms and SQL code for trauma and adverse experiences (TAE)

This file provides: (1) the full list of TAE search terms organised by thematic category, and (2) the SQL code used to search the SystmOne electronic health record database. Together these constitute the complete search strategy used in this service evaluation.

**Table S1.1 TAE search terms by thematic category**

| Category | Search terms | Notes |
| --- | --- | --- |
| 1. Trauma and stress-related | trauma, PTSD, acute stress | Broad trauma terminology |
| 2. Abuse and neglect | abuse, neglect, lack of basic care, unmet needs, unmet emotional needs, unmet developmental needs, failure to meet basic needs, caregiving failure | Direct indicators of maltreatment |
| 3. Violence and coercive control | violence, violent, violated, violating, violation, coercive control, abusive behaviour, controlling behaviour, threatening behaviour, aggressive behaviour, hostile outbursts, threatened safety, child cruelty | Interpersonal violence indicators |
| 4. Parental substance misuse | substance misuse, drug use, alcohol use, drug misuse, alcohol misuse, parent addicted, parental addiction, mother's alcohol, father's drug, caregiver alcohol | Household substance misuse |
| 5. Parental imprisonment | prison, custody, sentence, jail, remand | Criminal justice involvement |
| 6. Exploitation, grooming and trafficking | exploitation, exploited, groomed, grooming, taken advantage of, trafficked, cuckooing, county lines, abuse of trust | Child exploitation indicators |
| 7. ACEs and | adverse childhood experiences, ACE, child | Formal safeguarding |

| Category | Search terms | Notes |
| --- | --- | --- |
| safeguarding | protection, CP plan, child safeguarding, safeguarding, safeguarding concern, safeguarding issue, safeguarding alert, safeguarding plan, section 42 enquiry, safeguarding meeting, section 47 enquiry, social worker for child, MASH, referred to MASH, MASH referral, multi-agency safeguarding hub, safeguarding referral, safeguarding review, safeguarding investigation, subject of safeguarding, under safeguarding, on safeguarding list, referred to safeguarding, contacted safeguarding team, contacted MASH, MASH screening, MASH enquiry, children's social services, children's social care, child in need, CIN plan, LAC review, referred to social care | processes |
| 8. Care system experience | foster care, foster placement, fostered, children's home, residential home, residential unit, EHCP, care leaver, left care, in care, looked after child, local authority care, was taken into care, taken into care, allocated social worker, vulnerable individual, vulnerable person, vulnerable people, vulnerable adult, adult at risk, person at risk, at-risk individual, risk of harm, risk of abuse, vulnerable to harm, high-risk client, complex needs | Care system and vulnerability indicators |

*Note.* Search terms were applied as partial-match queries (SQL LIKE operator with wildcard characters) to capture variant spellings and clinical shorthand. Terms within each category were compiled from published literature on childhood adversity, safeguarding, and trauma-informed care. ACE = Adverse Childhood Experience; EHCP = Education, Health and Care Plan; MASH = Multi-Agency Safeguarding Hub; CIN = Child in Need; LAC = Looked After Child; CP = Child Protection.

#### SQL code

The following SQL code was used to search the SystmOne database. The full list of 8222 patient MRIDs (pseudonymised identifiers generated by the CRATE anonymisation system) was inserted at Step 1. Four example values are shown for illustrative purposes only.

```sql
-- ================================================================
-- ADHD WAITLIST & CASELOAD - TRAUMA AND ADVERSITY KEYWORD SEARCH
-- ================================================================

-- STEP 1: Define target MRIDs (pseudonymised patient identifiers)
-- All 8222 unique MRIDs from the ADHD waiting list and caseload
-- were inserted here. Four example values shown for illustration.
```

```sql
DECLARE @MRIDs TABLE (mrid NVARCHAR(50));
INSERT INTO @MRIDs (mrid) VALUES
('[MRID_1]'),
('[MRID_2]'),
('[MRID_3]'),
('[MRID_4]');
-- ... (8222 MRIDs total)

-- STEP 2: Drop temporary tables if re-running
IF OBJECT_ID('tempdb..#Step1') IS NOT NULL DROP TABLE #Step1;
IF OBJECT_ID('tempdb..#Step2') IS NOT NULL DROP TABLE #Step2;
IF OBJECT_ID('tempdb..#Step3') IS NOT NULL DROP TABLE #Step3;

-- STEP 3: Search S1_All_Text with TAE keyword filter
-- Extracts context snippets around first keyword match

SELECT f.*,
  SUBSTRING(f.TextField,
    CASE WHEN CHARINDEX('trauma', LOWER(f.TextField)) > 200
         THEN CHARINDEX('trauma', LOWER(f.TextField)) - 200
         ELSE 1 END, 1000) AS Snippet
INTO #Step1
FROM s1working.dbo.s1_all_text f
INNER JOIN @MRIDs m ON f.mrid = m.mrid
WHERE (
  LOWER(f.textfield) LIKE '%trauma%' OR
  LOWER(f.textfield) LIKE '%ptsd%' OR
  LOWER(f.textfield) LIKE '%acute stress%' OR
  LOWER(f.textfield) LIKE '%neglect%' OR
  LOWER(f.textfield) LIKE '%abuse%' OR
  LOWER(f.textfield) LIKE '%violence%' OR
  LOWER(f.textfield) LIKE '%coercive control%' OR
  LOWER(f.textfield) LIKE '%substance misuse%' OR
  LOWER(f.textfield) LIKE '%drug misuse%' OR
  LOWER(f.textfield) LIKE '%alcohol misuse%' OR
  LOWER(f.textfield) LIKE '%prison%' OR
  LOWER(f.textfield) LIKE '%custody%' OR
  LOWER(f.textfield) LIKE '%exploitation%' OR
  LOWER(f.textfield) LIKE '%grooming%' OR
  LOWER(f.textfield) LIKE '%adverse childhood experiences%' OR
  LOWER(f.textfield) LIKE '% ace %' OR
  LOWER(f.textfield) LIKE '%safeguarding%' OR
  LOWER(f.textfield) LIKE '%looked after child%' OR
  LOWER(f.textfield) LIKE '%foster care%' OR
  LOWER(f.textfield) LIKE '%in care%' OR
  LOWER(f.textfield) LIKE '%risk of harm%' OR
  LOWER(f.textfield) LIKE '%risk of abuse%'
```

```sql
  -- [Full keyword list as per Table S1.1 above]
);

-- STEP 4: Deduplicated results from S1_FreeText
;WITH FreeTextDedup AS (
  SELECT f.*,
    ROW_NUMBER() OVER (
      PARTITION BY f.mrid, f.IDEvent
      ORDER BY f.IDEvent) AS rn
  FROM S1Working.dbo.S1_FreeText f
  INNER JOIN @MRIDs m ON f.mrid = m.mrid
  WHERE (/* same keyword filter as Step 3 */)
)
SELECT * INTO #Step2 FROM FreeTextDedup WHERE rn = 1;

-- STEP 5: Deduplicated results from S1_Coded_Finding
;WITH CodedFindingDedup AS (
  SELECT c.*,
    ROW_NUMBER() OVER (
      PARTITION BY c.mrid, c.IDEvent
      ORDER BY c.IDEvent) AS rn
  FROM S1Working.dbo.S1_Coded_Finding c
  INNER JOIN @MRIDs m ON c.mrid = m.mrid
  WHERE (/* same keyword filter as Step 3 */)
)
SELECT * INTO #Step3 FROM CodedFindingDedup WHERE rn = 1;

-- STEP 6: View results
SELECT * FROM #Step1;  -- S1_All_Text
SELECT * FROM #Step2;  -- S1_FreeText
SELECT * FROM #Step3;  -- S1_Coded_Finding

-- STEP 7: Merge all results by event
SELECT
  COALESCE(s1.IDEvent, s2.IDEvent, s3.IDEvent) AS Unified_IDEvent,
  s1.*, s2.*, s3.*
FROM #Step1 s1
FULL OUTER JOIN #Step2 s2 ON s1.IDEvent = s2.IDEvent
FULL OUTER JOIN #Step3 s3
  ON COALESCE(s1.IDEvent, s2.IDEvent) = s3.IDEvent
ORDER BY Unified_IDEvent;

-- STEP 8: Count unique patients with at least one match
SELECT COUNT(DISTINCT mrid) AS UniqueMridCount
FROM (
  SELECT mrid FROM #Step1
  UNION
  SELECT mrid FROM #Step2
```

```
  UNION
  SELECT mrid FROM #Step3
) AS AllMrids;
```

*Note:* The SQL code shown above is an abbreviated and annotated version for publication purposes. The full keyword filter (Step 3) comprised over 80 search terms as listed in Table S1.1. MRIDs shown as placeholders; actual pseudonymised identifiers were generated by the CRATE anonymisation system and are not reproducible.

### Supplementary File 2

*Documentation of trauma and adverse experiences in adults referred for ADHD assessment: a retrospective electronic health record study*


Panchal P, Mastroyannopoulou K, Chiu K, Staley M


#### Classification framework for trauma and adverse experiences (TAE)

This file sets out the three-tier framework used to classify each keyword-matched entry by evidentiary strength, as described in the Methods (Classification of the quality of TAE evidence). All matched entries were classified manually by the first author, who judged the content of each entry against the tier definitions given in the Methods. Table S2.1 maps each search term (as listed in Supplementary File 1) to the tier it typically indicated in the absence of further context; this mapping guided manual classification. After manual classification, the mapping was also run as an automated hierarchical consistency check (Strong-evidence terms first, then Possible, then Mention-only). Where a single patient had entries at multiple tiers, the highest tier was used for patient-level classification.

**Note on negated and enquiry statements.** Because terms were applied as partial-match queries, matches include negated and routine-enquiry statements (e.g. 'no history of abuse'). These were recorded as Mention only where identified at manual review, and were excluded from analyses of documented evidence. The small number of entries ultimately coded Mention only suggests this separation was incomplete. However, a repeat precision check of the Strong tier (see the main-text Methods and Results) confirmed that 99.3% of sampled Strong-evidence entries were genuine, indicating that incomplete separation of negated statements did not materially inflate the Strong tier; the Possible tier was not separately validated.

**Illustrative examples.** The following synthetic examples illustrate how the content of an entry was judged against the tiers at manual classification. They are constructed for illustration only and are not drawn from patient records. *Strong evidence:* 'disclosed physical abuse by a former partner during assessment'; 'diagnosis of PTSD recorded following childhood sexual abuse'. *Possible evidence:* 'referral letter mentions past trauma, no further detail provided'; 'safeguarding meeting arranged, outcome not documented'. *Mention only / negative enquiry:* 'denies any history of abuse'; 'no safeguarding concerns identified at triage'.

**Table S2.1** *Mapping of search terms to evidentiary tiers*

| Evidence tier | Search terms |
|---|---|
| Strong evidence | abuse, neglect, violence, violent, violated, violating, violation, coercive control, abusive behaviour, controlling behaviour, threatening behaviour, aggressive behaviour, hostile outbursts, threatened safety, child cruelty, exploited, exploitation, groomed, grooming, trafficked, cuckooing, county lines, abuse of trust, taken advantage of, caregiving failure, failure to meet basic needs, lack of basic care, drug misuse, alcohol misuse, substance misuse, parent addicted, parental addiction, mother's alcohol, father's drug, caregiver alcohol |
| Possible evidence | trauma, PTSD, acute stress, unmet needs, unmet emotional needs, unmet developmental needs, adverse childhood experiences, " ace ", prison, custody, sentence, jail, remand, child protection, CP plan, child safeguarding, safeguarding, safeguarding concern, safeguarding issue, safeguarding alert, safeguarding plan, section 42 enquiry, safeguarding meeting, section 47 enquiry, social worker for child, MASH, referred to MASH, MASH referral, multi-agency safeguarding hub, information shared with MASH, safeguarding referral, safeguarding review, safeguarding investigation, subject of safeguarding, under safeguarding, on safeguarding list, referred to safeguarding, contacted safeguarding team, contacted MASH, MASH screening, MASH enquiry, |

| | |
|---|---|
| | children's social services |
| Mention only | vulnerable individual, vulnerable person, vulnerable people, vulnerable adult, adult at risk, person at risk, at-risk individual, risk of harm, risk of abuse, vulnerable to harm, high-risk client, complex needs, vulnerable client, vulnerable in the community, socially vulnerable, client with LD, individual with learning disability, person with LD, learning-disabled person, person with severe mental illness, person at risk of exploitation, at risk of neglect, at risk of exploitation, concerns about vulnerability, support for vulnerable adults, children's social care, child in need, CIN plan, LAC review, referred to social care, taken into care, allocated social worker, foster care, foster placement, fostered, children's home, residential home, residential unit, care leaver, left care, in care, looked after child, local authority care, was taken into care |

*Note. Term lists show the tier each term typically indicated in the absence of further context; the final tier of each entry was assigned manually from the entry's content against the Methods definitions, so an entry containing a term could be assigned a different tier where its content warranted (for example, a negated statement containing 'abuse' was recorded as Mention only, and an entry documenting actual care-system experience could be assigned a higher tier). Quotation marks around ' ace ' denote the space-padded form used to avoid matching substrings (e.g. 'face'). LD = learning disability; CP = child protection; CIN = child in need; LAC = looked-after child; MASH = Multi-Agency Safeguarding Hub. A Visual Basic for Applications (VBA) macro implementing the hierarchical mapping, used as a post-classification consistency check, is available from the corresponding author on request.*

### Supplementary File 3

*Documentation of trauma and adverse experiences in adults referred for ADHD assessment: a retrospective electronic health record study*


Panchal P, Mastroyannopoulou K, Chiu K, Staley M


#### Frequency of trauma and adverse experiences (TAE) terms identified in the dataset

This file provides the observed frequency of each TAE-related term across the 10,843 matched entries, complementing the full search-term list and SQL code provided in Supplementary File 1.

**Table S3.1 Frequency of TAE-related terms identified in clinical records**

| TAE-related phrase | Instances (n) |
| --- | --- |
| Abuse | 11,126 |
| Neglect | 5,095 |
| Risk of abuse | 2,854 |
| Safeguarding | 2,365 |
| Custody | 1,543 |
| Trauma | 1,031 |
| Exploitation | 832 |
| Safeguarding concern | 665 |
| Risk of harm | 594 |
| Prison | 486 |
| Social care | 379 |
| Looked after child | 373 |
| Sentence | 256 |
| Vulnerable people | 235 |
| Remand | 187 |
| Grooming | 131 |
| Foster care | 92 |

| **TAE-related phrase** | **Instances (n)** |
| --- | --- |
| EHCP | 59 |
| Jail | 56 |
| In care | 54 |
| Vulnerable individual | 51 |
| Groomed | 44 |
| County lines | 39 |
| Taken advantage of | 38 |
| At-risk | 35 |
| MASH | 31 |
| Child safeguarding | 24 |
| Vulnerable person | 12 |
| Fostered | 12 |

*Note.* Counts reflect the total number of instances of each term across the dataset, not the number of matched entries. A single entry may contain a term more than once and may contain several different terms, so instance counts for individual terms can exceed the total of 10,843 matched entries and should not be summed. Counts include instances within enquiry-only and negated statements (e.g. 'no history of abuse') and therefore exceed the number of confirmed trauma exposures. EHCP = Education, Health and Care Plan; MASH = Multi-Agency Safeguarding Hub. Full keyword list available in Supplementary File 1.

### Supplementary File 4

*Documentation of trauma and adverse experiences in adults referred for ADHD assessment: a retrospective electronic health record study*


Panchal P, Mastroyannopoulou K, Chiu K, Staley M


#### TAE documentation by year and evidence tier

This file provides the year-by-year distribution of TAE-containing entries by evidence tier. These data constitute the source data for Figure 1 in the main manuscript.

**Table S4.1 TAE documentation by year and evidence tier (source data for Figure 1)**

| Year | Mention only (n) | Possible evidence (n) | Strong evidence (n) | Total (n) |
| --- | --- | --- | --- | --- |
| 2007 | 0 | 0 | 13 | 13 |
| 2008 | 0 | 0 | 2 | 2 |
| 2011 | 0 | 0 | 2 | 2 |
| 2012 | 0 | 0 | 11 | 11 |
| 2013 | 0 | 1 | 24 | 25 |
| 2014 | 0 | 3 | 60 | 63 |
| 2015 | 0 | 7 | 38 | 45 |
| 2016 | 0 | 3 | 50 | 53 |
| 2017 | 0 | 19 | 46 | 65 |
| 2018 | 0 | 52 | 25 | 77 |
| 2019 | 0 | 70 | 9 | 79 |
| 2020 | 0 | 105 | 32 | 137 |
| 2021 | 0 | 280 | 1,073 | 1,353 |
| 2022 | 0 | 641 | 1,897 | 2,538 |
| 2023 | 0 | 503 | 1,877 | 2,380 |
| 2024 | 0 | 590 | 2,010 | 2,600 |
| 2025 | 0 | 47 | 265 | 312 |
| **Total (inc. 1088 undated)** | **6** | **3,272** | **7,565** | **10,843** |

*Note.* The Total row includes 1,088 entries associated with the date value '1900' (a SystmOne system default for missing event dates), comprising 6 Mention Only, 951 Possible evidence, and 131 Strong evidence entries. These are excluded from year-by-year rows but retained in column totals. Data from 2025 represent a partial year. Years with zero entries (2009, 2010) are omitted from this table but shown in Figure 1.

### Supplementary File 5

*Documentation of trauma and adverse experiences in adults referred for ADHD assessment: a retrospective electronic health record study*


Panchal P, Mastroyannopoulou K, Chiu K, Staley M


#### Documentation of trauma and adverse experiences (TAE) by Trust organisational group and documenting service

This file provides the full breakdown of TAE-containing entries by Trust organisational group and by documenting service description. These distributions are summarised in the Results of the main manuscript but, given that the majority of entries lacked a group or service identifier, the tables are presented here rather than in the main text.

**Table S5.1 TAE documentation by Trust organisational group**

| | Mention only (n) | Possible evidence (n) | Strong evidence (n) | Total (n) |
| --- | --- | --- | --- | --- |
| Group 1 (OPAC) | — | 79 | 14 | 93 |
| Group 2 (CYPF) | 3 | 203 | 304 | 510 |
| Group 4 (Adult and Specialist) | 3 | 1588 | 2972 | 4563 |
| Group 5 (Trust Wide) | — | 125 | 10 | 135 |
| Groups 44 & 45 (data error) | — | 1 | 3 | 4 |
| Untagged / no group | — | 1276 | 4262 | 5538 |
| **Total** | **6** | **3272** | **7565** | **10 843** |

*Note. Group names: 1 = Older People’s and Adult Community (OPAC); 2 = Children, Young People and Families (CYPF); 4 = Adult and Specialist Mental Health; 5 = Trust Wide. Groups 44 and 45 represent data-entry errors in the source system. 'Untagged' entries had no Trust organisational group identifier recorded. Counts reflect TAE-containing entries.*

**Table S5.2 TAE documentation by named service description**

| | Mention only (n) | Possible evidence (n) | Strong evidence (n) | Total (n) |
| --- | --- | --- | --- | --- |
| Community Paediatrics Service | — | 3 | 17 | 20 |
| Paediatric Speech & Language Therapy | — | — | 4 | 4 |
| Enhanced Primary Care Mental Health Service | — | 472 | 21 | 493 |
| School Nursing | — | 64 | 172 | 236 |
| Untagged / no service description | 6 | 2733 | 7351 | 10 090 |
| **Total** | **6** | **3272** | **7565** | **10 843** |

*Note. Service description = SystmOne documenting service recorded for each entry. 'Untagged' entries had no service description recorded (e.g. legacy imports or untagged notes), accounting for 93.1% of all entries. Counts reflect TAE-containing entries.*

### Supplementary File 6

*Documentation of trauma and adverse experiences in adults referred for ADHD assessment: a retrospective electronic health record study*


Panchal P, Mastroyannopoulou K, Chiu K, Staley M


#### Full breakdown of trauma and adverse experiences (TAE) documentation by structured template and questionnaire

This file provides the complete template-level breakdown of TAE-containing entries across all named structured templates and questionnaires in the dataset. Table 2 in the main manuscript shows only templates contributing ≥14 entries; all named templates with mappable entries are shown here.

**Table S6.1 TAE documentation across structured templates and questionnaires** *(all templates)*

| Template / questionnaire name | Mention only (n) | Possible evidence (n) | Strong evidence (n) | Total (n) |
| --- | --- | --- | --- | --- |
| Trust Adults & OPMH FRS Telephone Triage | — | 3 | 2617 | 2620 |
| Trust Risk Assessment | 5 | 780 | 213 | 998 |
| Trust LADs: Adult Vulnerability Screen | — | 142 | 97 | 239 |
| Trust FRS Frequent Caller Triage | — | 97 | 3 | 100 |
| Trust LADs: Mental Health Treatment Requirement | — | 17 | 6 | 23 |
| Trust International Trauma Questionnaire | — | 12 | 2 | 14 |
| Trust AMHP Report Form SOC323 | 1 | 88 | 9 | 98 |
| Trust Care Plan — Main — Adults & OPMH | — | 45 | 12 | 57 |
| Trust HoNOS-CA | — | 11 | 11 | 22 |
| Trust Care Plan — Crisis Plan — | — | 16 | — | 16 |

| **Template / questionnaire name** | **Mention only (n)** | **Possible evidence (n)** | **Strong evidence (n)** | **Total (n)** |
|---|---|---|---|---|
| Adults & OPMH | | | | |
| Trust CYP FRS Telephone Triage | — | 7 | 32 | 39 |
| Trust LADs: Risk Management & Intervention Plan | — | 7 | 7 | 14 |
| Trust DONT USE LADs: Young Persons Vulnerability Screen | — | 14 | 2 | 16 |
| Trust AIM 2015 Start | — | 4 | 1 | 5 |
| Trust CAADA / DASH Risk Assessment | — | — | 7 | 7 |
| Trust Trusted Assessment for Referral Hub | — | 1 | 14 | 15 |
| Trust Safeguarding Additional Referral Information | — | 25 | — | 25 |
| Trust Enhanced Observation Recording Form | — | 14 | — | 14 |
| Trust Frequent Caller Agreed Plan | — | 7 | — | 7 |
| Trust CAARMS | — | 13 | — | 13 |
| Trust Perinatal Well Being Plan | — | 1 | — | 1 |
| Trust MHA — Section 136 RAVE Assessment | — | 1 | — | 1 |
| Trust Capacity to Consent to Inpatient Admission | — | 1 | — | 1 |
| Trust Individual Patient Placement Agreement | — | 3 | — | 3 |
| Trust Severe Multiple Disadvantage (SMD) | — | 1 | — | 1 |
| Trust Shared Formulation and Assessment Form | — | 1 | — | 1 |
| Trauma-informed psychological service interventions | — | 3 | — | 3 |
| Untagged / no template name | — | 1921 | 4526 | 6447 |
| **Total (all listed templates)** | **6** | **3235** | **7559** | **10 800** |

*Note.* Counts reflect TAE-containing entries. '—' indicates zero entries. 'Untagged' entries were not associated with any named template, consistent with the predominance of free-text documentation. The listed templates account for 10 800 of the 10 843 matched entries; 43 entries (0.4%) had template metadata that could not be mapped to a listed template and are not shown. OPMH = Older People's Mental Health; FRS = First Response Service; LADs = Liaison and Diversion Service; AMHP = Approved Mental Health Professional; HoNOS-CA = Health of the Nation Outcome Scales for Children and Adolescents; CAARMS = Comprehensive Assessment of At-Risk Mental States; CAADA/DASH = Coordinated Action Against Domestic Abuse / Domestic Abuse, Stalking and Honour-Based Violence; MHA = Mental Health Act; SMD = Severe Multiple Disadvantage.

### Supplementary File 7

*Documentation of trauma and adverse experiences in adults referred for ADHD assessment: a retrospective electronic health record study*


Panchal P, Mastroyannopoulou K, Chiu K, Staley M


#### Full breakdown of trauma and adverse experiences (TAE) documentation by named clinical team

This file provides the complete team-level breakdown of TAE-containing entries across named clinical teams in the dataset. Table 2 in the main manuscript shows only teams contributing ≥43 entries; all mappable teams are shown here. The listed teams account for 10 822 of the 10 843 matched entries; the remaining 21 entries (0.2%) had team metadata that could not be mapped to a listed team and are not shown.

**Table S7.1 TAE documentation by named clinical team** *(all teams)*

| Team name | Mention only (n) | Possible evidence (n) | Strong evidence (n) | Total (n) |
|---|---|---|---|---|
| Specialist centre 1 | — | 26 | 6 | 32 |
| Research unit | — | 1 | 1 | 2 |
| Adult ADHD | — | 7 | 36 | 43 |
| Arts Therapies | — | 1 | 1 | 2 |
| Arts Therapies Adult | — | 1 | — | 1 |
| Adult Locality Team 1 | — | 22 | 8 | 30 |
| AMHP Team 1 | — | 29 | 3 | 32 |
| Community neighbourhood team | — | 2 | — | 2 |
| Adult Locality Team 2 | — | 7 | 1 | 8 |
| NHS Talking Therapies service | — | — | 2 | 2 |
| Stalking Intervention Project | — | 1 | — | 1 |
| Early Intervention in Psychosis (EIP) | — | 17 | 2 | 19 |

| Team name | Mention only (n) | Possible evidence (n) | Strong evidence (n) | Total (n) |
|---|---|---|---|---|
| service 1 | | | | |
| Early Intervention in Psychosis (EIP) service 2 | — | 2 | — | 2 |
| Early Intervention in Psychosis (EIP) service 3 | — | 11 | 11 | 22 |
| Early Intervention in Psychosis (EIP) service 4 | — | 23 | 5 | 28 |
| CAMHS Assessment | — | — | 7 | 7 |
| CAMHS Crisis Assessment Team | — | 6 | 2 | 8 |
| CAMHS Home Treatment Team | — | 6 | 4 | 10 |
| CAMHS South Oncall / Duty | — | 1 | — | 1 |
| CAMHS Substance Use Service | — | 15 | 1 | 16 |
| Central ADHD CAMHS | — | 1 | — | 1 |
| Central ASD CAMHS | — | 1 | — | 1 |
| Lifespan Autism Spectrum Service | — | 2 | — | 2 |
| Community Eating Disorders Service | — | 19 | — | 19 |
| Core Central CAMHS | — | 1 | — | 1 |
| Core North CAMHS | — | 2 | — | 2 |
| Core South CAMHS | — | 7 | — | 7 |
| Trust Safeguarding Adults | — | 25 | — | 25 |
| CRHTT North | — | 43 | 6 | 49 |
| CRHTT South | — | 19 | 3 | 22 |
| Dual Diagnosis and Outreach Team | — | 3 | 1 | 4 |
| Eating Disorders CAMHS | — | 5 | 1 | 6 |
| EDT AMHP Team | — | 7 | 1 | 8 |
| FCAMHS (Forensics) | — | 4 | 3 | 7 |
| Adult Locality Team 3 | — | 20 | 2 | 22 |
| First Response Service | 1 | 122 | 2573 | 2696 |
| Acute hospital liaison psychiatry & adult inpatients (Site 1) | — | 27 | 3 | 30 |
| Adult Locality Team 4 | — | 13 | 7 | 20 |
| AMHP Team 2 | — | 14 | — | 14 |
| Integrated Community Support Team | — | 1 | — | 1 |

| Team name | Mention only (n) | Possible evidence (n) | Strong evidence (n) | Total (n) |
| --- | --- | --- | --- | --- |
| Individual Placement and Support (IPS) | — | 4 | — | 4 |
| Liaison and Diversion Service | — | 331 | 211 | 542 |
| Adult inpatient ward 1 | — | 10 | — | 10 |
| Adult inpatient ward 2 | — | 24 | 1 | 25 |
| Adult inpatient ward 3 | — | 2 | — | 2 |
| North ADHD CAMHS | 3 | 38 | 3 | 44 |
| Adult inpatient ward 4 (Treatment) | — | 65 | 5 | 70 |
| Adult inpatient ward 5 (Treatment) | — | 2 | — | 2 |
| Adult inpatient ward 6 (AAU + MoD) | — | 13 | 1 | 14 |
| Adult inpatient ward 7 (Recovery) | — | 22 | — | 22 |
| OPMH CRHTT — North | — | 5 | — | 5 |
| OPMH CRHTT — South | — | — | 2 | 2 |
| OPMH Referral Admin | — | 1 | — | 1 |
| Out of area placements | — | 3 | — | 3 |
| Perinatal North | — | 34 | 13 | 47 |
| Perinatal South | — | 36 | 7 | 43 |
| Personality Disorder Community Service | — | 23 | 6 | 29 |
| Personality Disorders Community Service — locality 1 | — | 2 | — | 2 |
| Personality Disorders Community Service — locality 2 | — | 1 | 3 | 4 |
| Personality Disorders Community Service — locality 3 | — | 1 | — | 1 |
| AMHP Team 3 | 1 | 11 | 2 | 14 |
| Acute hospital liaison psychiatry, Core 24 (Site 2) | — | 26 | 5 | 31 |
| Adult Locality Team 5 | — | 22 | 3 | 25 |
| Adult Locality Team 6 | — | 10 | — | 10 |
| Specialist centre 2 | — | 2 | — | 2 |
| Primary Care Social Care Team | — | 1 | — | 1 |
| Psychiatric outpatient clinic | — | 1 | — | 1 |
| Trauma-informed psychological | — | 4 | — | 4 |

| Team name | Mention only (n) | Possible evidence (n) | Strong evidence (n) | Total (n) |
| --- | --- | --- | --- | --- |
| service 1 | | | | |
| Trauma-informed psychological service 2 | — | 5 | — | 5 |
| Trauma-informed psychological service 3 | — | 7 | 2 | 9 |
| RCT — North | — | 1 | — | 1 |
| Relational and Emotional Difficulties Service | 1 | 16 | 18 | 35 |
| Section 136 Suite | — | 14 | — | 14 |
| South ADHD CAMHS | — | 11 | 5 | 16 |
| South ASD CAMHS | — | 3 | — | 3 |
| South Learning Disability CAMHS | — | 2 | — | 2 |
| Staff Mental Health Service | — | — | 2 | 2 |
| Stepped Care Therapy service 1 | — | 3 | — | 3 |
| Stepped Care Therapy service 2 | — | 1 | — | 1 |
| Specialist inpatient unit | — | 21 | 7 | 28 |
| Victim Pathfinder Service | — | 1 | — | 1 |
| Adult eating-disorders inpatient ward | — | 2 | — | 2 |
| Older people's inpatient ward | — | — | 1 | 1 |
| Children & young people's emotional wellbeing service | — | 1 | 9 | 10 |
| Untagged / no team identifier | — | 1960 | 4564 | 6524 |
| **Total (all listed teams)** | **6** | **3256** | **7560** | **10 822** |

*Note.* Counts reflect TAE-containing entries, not unique patients. '—' indicates zero entries. Team, ward and service names have been generalised to remove location-specific identifiers; counts are unaffected. Untagged entries had no team identifier recorded in SystmOne metadata (e.g., legacy imports). CRHTT = Crisis Resolution and Home Treatment Team; AMHP = Approved Mental Health Professional; CAMHS = Child and Adolescent Mental Health Services; OPMH = Older People's Mental Health; IPS = Individual Placement and Support. *The listed teams account for 10 822 of the 10 843 matched entries; 21 entries (0.2%) had team metadata that could not be mapped to a named team and are not shown.*

### STROBE-RECORD checklist

**Manuscript:** Documentation of trauma and adverse experiences in adults referred for ADHD assessment: a retrospective electronic health record study

**Checklist:** STROBE statement with the RECORD extension for observational studies using routinely collected health data (Benchimol et al., 2015). Locations refer to the manuscript section; page numbers to be added after final typesetting.

| Item | STROBE / RECORD requirement (abbreviated) | Location in manuscript |
| --- | --- | --- |
| 1(a) | Indicate the study design in the title or abstract | Title (“retrospective electronic health record study”); Abstract, Method |
| RECORD 1.1 | State the type of routinely collected data used | Title and Abstract (“electronic health record”) |
| RECORD 1.2 | Give the geographic region and timeframe | Abstract, Aims (“East of England”); Abstract, Method (“all time periods”); Methods, Data sources (extraction September 2025) |
| RECORD 1.3 | State whether databases were linked | Not applicable; single EHR system (SystmOne), no linkage |
| 1(b) | Informative, balanced abstract | Abstract |
| 2 | Background and rationale | Introduction (Background; Service context; The present evaluation) |
| 3 | State the objectives | Introduction, The present evaluation (final paragraph) |
| 4 | Present key elements of study design | Methods, Study design |
| 5 | Describe the setting, locations, and relevant dates | Introduction, Service context; Methods, Data sources and participants |
| 6(a) | Give eligibility criteria and selection of participants | Methods, Data sources and participants (full waiting list and active caseload; no exclusion criteria) |
| RECORD 6.1 | List codes or algorithms used to select the population | Methods, Data sources and participants; population defined administratively (clinic waiting list and caseload) |
| RECORD 6.2 | Reference any validation of the selection codes or algorithms | Not undertaken; noted implicitly in Limitations (referral status could not be determined from metadata) |

| Item | STROBE / RECORD requirement (abbreviated) | Location in manuscript |
| --- | --- | --- |
| RECORD 6.3 | If linkage, provide a data-flow diagram | Not applicable |
| 7 | Clearly define all variables | Methods, Search strategy; Classification of the quality of TAE evidence |
| RECORD 7.1 | Provide the complete list of codes/algorithms used to classify exposures and outcomes | Supplementary File 1 (search terms and SQL); Supplementary File 2 (classification framework) |
| 8 | Give sources of data and details of methods of assessment | Methods, Data sources and participants; Search strategy |
| 9 | Describe efforts to address potential sources of bias | Methods, Classification (Mention-only tier excluded from exposure analyses; blinded precision check); Limitations |
| 10 | Explain how the study size was arrived at | Methods, Data sources and participants (whole-population sample, N = 8,222) |
| 11 | Explain how quantitative variables were handled | Methods, Statistical analysis (documentation-volume strata for sensitivity analysis) |
| 12(a) | Describe all statistical methods | Methods, Statistical analysis (descriptive only) |
| 12(b) | Methods for subgroups and interactions | Not applicable (no inferential subgroup analysis) |
| 12(c) | How missing data were addressed | Methods, Statistical analysis; Results, Temporal trend (undated ‘1900’ entries retained but excluded from trends) |
| 12(d) | Cohort/case-control/cross-sectional specifics | Not applicable |
| 12(e) | Describe any sensitivity analyses | Methods, Statistical analysis; Results, Sensitivity to documentation volume |
| RECORD 12.1 | State the extent of investigators’ access to the database population | Methods, Data sources and participants; Methods, Ethical standards (de-identified dataset, Trust secure environment) |
| RECORD 12.2 | Provide information on data cleaning | Methods, Search strategy (deduplication); Results, Temporal trend (handling of ‘1900’ default dates) |
| RECORD 12.3 | State whether the study included person-level linkage and how quality was evaluated | Not applicable |
| 13 | Report numbers of individuals at | Results, Sample overview |

| Item | STROBE / RECORD requirement (abbreviated) | Location in manuscript |
| --- | --- | --- |
| | each stage | |
| RECORD 13.1 | Describe in detail the selection of included persons | Results, Sample overview; Methods, Data sources and participants |
| 14 | Give characteristics of study participants | Results, Sample overview; Patient-level classification |
| 15 | Report outcome data | Results, Patient-level classification; Frequency of TAE-related terms |
| 16 | Give main results | Results (all subsections); Tables 1-2; Figure 1 |
| 17 | Report other analyses done | Results, Sensitivity to documentation volume |
| 18 | Summarise key results with reference to objectives | Discussion, opening paragraph |
| 19 | Discuss limitations, sources of bias and imprecision | Discussion, Limitations |
| RECORD 19.1 | Discuss the implications of using data not created for research (misclassification, missing data, changing practice over time) | Discussion, Limitations (keyword trade-offs, metadata completeness); The value and limits of routinely collected EHR data; Temporal trend interpretation |
| 20 | Give a cautious overall interpretation | Discussion; Conclusions |
| 21 | Discuss generalisability | Discussion, Limitations (single-Trust setting) |
| 22 | Give the source of funding | Declarations, Funding |
| RECORD 22.1 | Provide information on how to access supplemental information (protocol, code, data) | Declarations, Data availability; Supplementary Files 1-2 (SQL code, classification framework and macro availability) |
